# Virtual Shared Medical Appointments for Alcohol-Associated Liver Disease: A Quality Improvement Study of Implementation, Reach, and Acceptability

**DOI:** 10.64898/2026.12.11.26370216

**Authors:** Akhil Anand, Wilhemina Koomson, Meghan Reagan, Mariah Husted, Austin Minnick, Angela Dockus, Aswini Ramachandra Srinivasulu Chetty, Yee Hui Yeo

**Affiliations:** Department of Psychiatry and Psychology, Cleveland Clinic, Cleveland, Ohio, USA; Department of Psychiatry, University Hospitals Cleveland Medical Center, Cleveland, Ohio, USA; Department of Gastroenterology and Hepatology, Cleveland Clinic, Cleveland, Ohio, USA; Multidisciplinary Alcohol-associated Liver Disease Program (MAP), Cleveland Clinic, Cleveland, Ohio, USA; Department of Psychiatry, Mass General Brigham / Harvard Medical School, Boston, Massachusetts, USA; Department of Cardiovascular Medicine, Cleveland Clinic, Cleveland, Ohio, USA

**Keywords:** shared medical appointment, alcohol-associated liver disease, alcohol use disorder, liver transplantation, telemedicine

## Abstract

**Objectives:** Alcohol use disorder (AUD) drives progression of alcohol-associated liver disease (ALD), yet engagement in AUD treatment is poor. Shared medical appointments (SMAs), billable group visits that combine individual medical management with group education and peer support, have not been described in ALD. We evaluated the implementation, reach, and acceptability of two virtual SMA programs in a multidisciplinary ALD clinic.

**Methods:** In this single-center quality-improvement evaluation (July 2025–July 2026), monthly virtual SMAs co-led by an addiction psychiatrist and a transplant social worker served non-transplant patients with ALD and AUD, and liver transplant recipients with ALD (22 of 24 had returned to drinking). Reach was the proportion of eligible patients attending ≥1 session. Attenders completed a telephone acceptability survey.

**Results:** Of 136 eligible patients, 39 (28.7%) attended at least one of 12 sessions: 13 of 24 (54.2%) post-transplant and 26 of 112 (23.2%) non-transplant patients. Of attenders, 6 of 13 (46%) post-transplant and 6 of 26 (23%) non-transplant patients returned. Attendance did not differ by demographics, insurance, or neighborhood deprivation (median Area Deprivation Index percentile 70). Thirty-six attenders (92%) completed the survey. Median satisfaction was 9 of 10. Communication and peer support were rated above educational content (p < 0.001), and 44% would have preferred an individual visit.

**Conclusions:** Virtual SMAs were feasible and acceptable to patients who attended; uptake was greatest among transplant recipients, but overall reach was modest. SMAs may complement, rather than replace, individual addiction care in ALD; effects on drinking and liver outcomes require comparative study.

## Introduction

Alcohol-associated liver disease (ALD) is a leading and rising cause of liver-related illness and death, and most patients with ALD also have alcohol use disorder (AUD).^1^ Continued drinking is the strongest determinant of disease progression, transplant candidacy, and survival, so treating AUD is central to changing the course of ALD, and the American College of Gastroenterology recommends multidisciplinary care that integrates AUD treatment.^2^ Yet addiction treatment is rarely integrated into hepatology care, and engagement in AUD treatment is poor. Liver and addiction care are often delivered separately, adding burden for a population facing stigma, ambivalence about treatment, and medical and psychiatric comorbidity.^3–5^

Shared medical appointments (SMAs) are a care-delivery model designed to address these barriers. An SMA is not a class or a support group but a billable medical visit: several patients with a common condition are seen together, typically for about 90 minutes, by a clinician who can prescribe and a facilitator such as a nurse, social worker, or psychologist.^6^ Each patient receives individualized assessment and management, documented and billed as a standard visit, while the other patients listen, ask questions, and share their own experience. The model is intended to extend clinician time, reinforce key messages across many patients at once, and add group education and peer support that individual visits cannot provide.^6,7^ SMAs are established in diabetes, hypertension, and obesity^8,9^ and have been adopted in addiction care,^10–13^ but almost entirely for opioid use disorder; in a recent systematic review, only one study included AUD and none addressed ALD.^14^

Our Multidisciplinary Alcohol-associated Liver Disease Program (MAP) clinic delivers integrated ALD and AUD care and has been associated with improvements in liver injury, disease severity, alcohol use, and hospital utilization.^15^ To extend the reach and frequency of this care, the clinic developed two virtual SMA programs: one for non-transplant patients with ALD and AUD, and one for liver transplant recipients with ALD, most of whom had returned to drinking and in whom continued alcohol use threatens graft survival. Our aim was to evaluate the implementation, reach, and acceptability of these programs. Because a care-delivery model cannot be tested for effectiveness until patients are shown to take it up and find it acceptable, we designed this as an implementation evaluation.^16^ We hypothesized a priori that virtual SMAs could be sustained monthly for one year with existing staff, that attenders would rate them as acceptable, and that reach would be higher in the post-transplant program, whose patients are engaged in structured lifelong follow-up.

## Methods

### Design and ethics

We conducted a single-center quality-improvement evaluation framed by established implementation-outcome definitions,^16^ and report it according to SQUIRE 2.0^17^ (checklist appended). Cleveland Clinic Research Administration determined on February 9, 2026, that the evaluation did not constitute human-subjects research, and it was therefore exempt from Institutional Review Board review. Verbal informed consent was obtained from all patients before survey administration.

### Setting and SMA format

Sessions were delivered by video (Zoom; Zoom Video Communications, San Jose, CA). Virtual delivery was chosen for practical reasons: MAP serves patients across Ohio, many of whom travel long distances, a substantial proportion have decompensated cirrhosis, and some cannot drive because of hepatic encephalopathy or alcohol-related license restrictions, making monthly in-person groups of 6 to 10 patients impractical. Patients were already established in the clinic, so the visits did not require physical examination.

Each 90-minute session was co-led by an addiction psychiatrist and a transplant social worker (Figure 1). Both clinicians opened the session with the whole group, explained the SMA format for first-time attenders, and reviewed group agreements, including confidentiality, taking turns, and the option not to share. Each patient then introduced themselves and asked any question they had; the clinicians answered in front of the group and invited other patients to respond, as in standard SMAs.^6^ The session then ran in two parallel parts: the psychiatrist met patients one at a time in a private breakout room to address medication, medical, and psychiatric concerns, while the social worker led a topic-based discussion on themes such as self-forgiveness, boundaries, and communication. The psychiatrist then rejoined the group. Because disclosing drinking or psychiatric symptoms in front of others may be a particular barrier in AUD, each patient could raise any concern in the group or privately.

**Figure 1.**
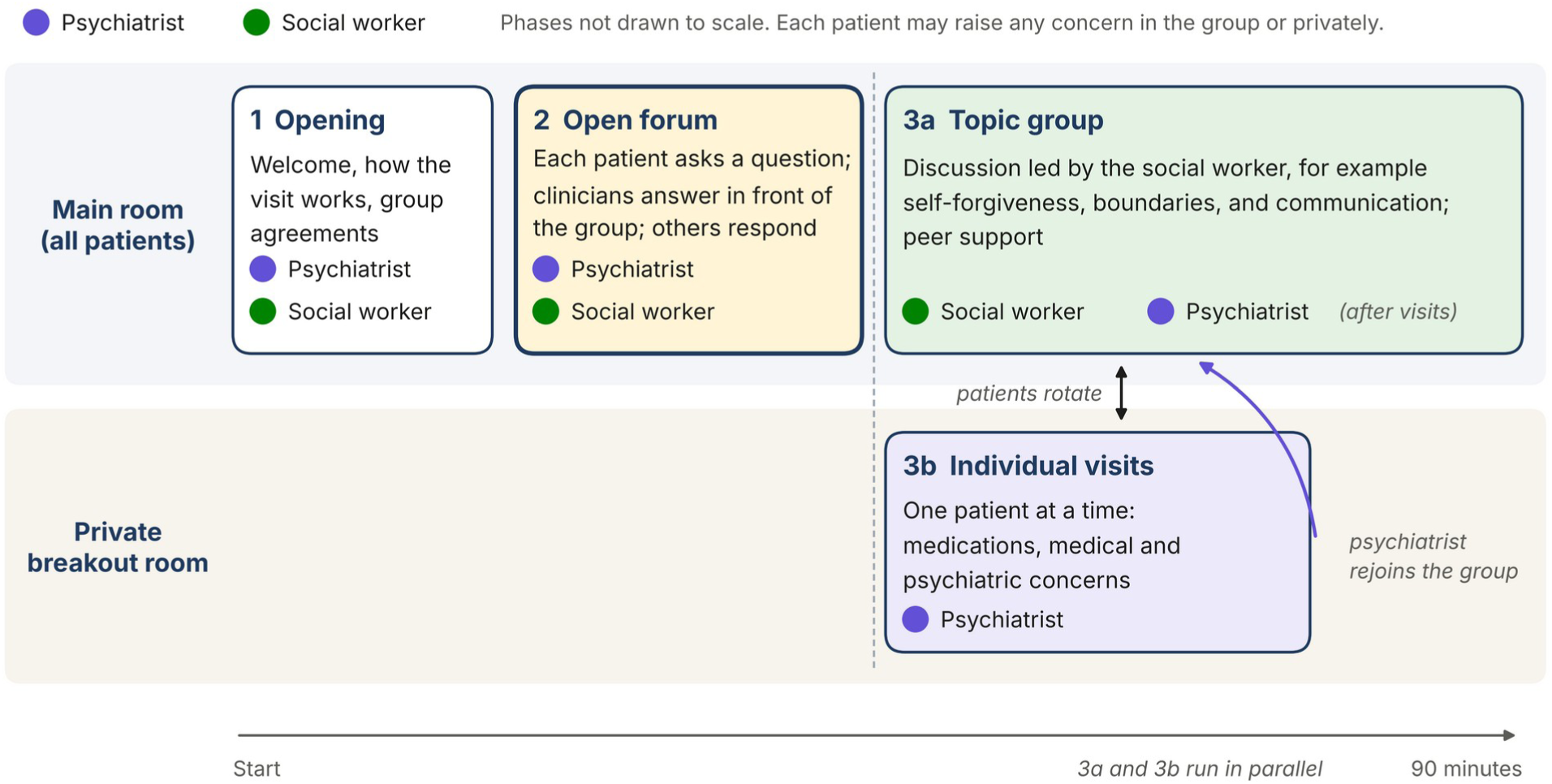
Format of the virtual shared medical appointment (SMA). Each 90-minute video session opened with the whole group: both clinicians reviewed how the visit works and the group agreements, and each patient then asked a question that the clinicians answered in front of the group. The session then ran in two parallel tracks: a social worker–led topic group in the main room and private individual visits with the addiction psychiatrist in a breakout room, after which the psychiatrist rejoined the group. Patients could raise any concern in the group or privately.

Only the psychiatrist billed: each patient’s encounter was documented and billed as a level 3 or level 4 established-patient evaluation and management visit, depending on complexity, and the social worker’s group component was not billed separately. Patients were therefore charged slightly less than for a standard individual visit, with no separate charge for the group component. Sessions targeted 6 to 10 patients, were held approximately monthly, and alternated between the two programs, with non-transplant sessions scheduled about twice as often because that population was larger.

### Eligible population

Eligible patients were established MAP clinic patients seen at least once during the evaluation period. MAP clinic enrollment requires age 18 years or older, Ohio residence, alcohol use within the preceding 6 months, and willingness to engage with mental health providers and consider AUD treatment, together with either (1) alcohol-associated cirrhosis or alcohol-associated hepatitis, established by biopsy, imaging, elastography (>20 kPa), or laboratory criteria, in patients not being evaluated or listed for transplantation (patients deemed ineligible after transplant evaluation may enroll), or (2) liver transplantation for ALD more than 1 year earlier with subsequent return to alcohol use. SMA eligibility additionally required English proficiency. Patients not seen during the period were excluded. The SMA was offered by clinicians during routine visits, and invitations were not recorded; the denominator therefore reflects all patients who could have been offered the SMA, drawn from a single subspecialty clinic rather than from all patients with ALD in the health system. Of the 24 post-transplant patients, 22 had returned to drinking after transplantation; the other two were MAP patients who attended the non-transplant SMA, underwent transplantation during follow-up, and then attended the post-transplant SMA; both are analyzed in the post-transplant program. Twelve sessions were held between July 11, 2025 and July 13, 2026. Patient flow is shown in Figure 2.

**Figure 2.**
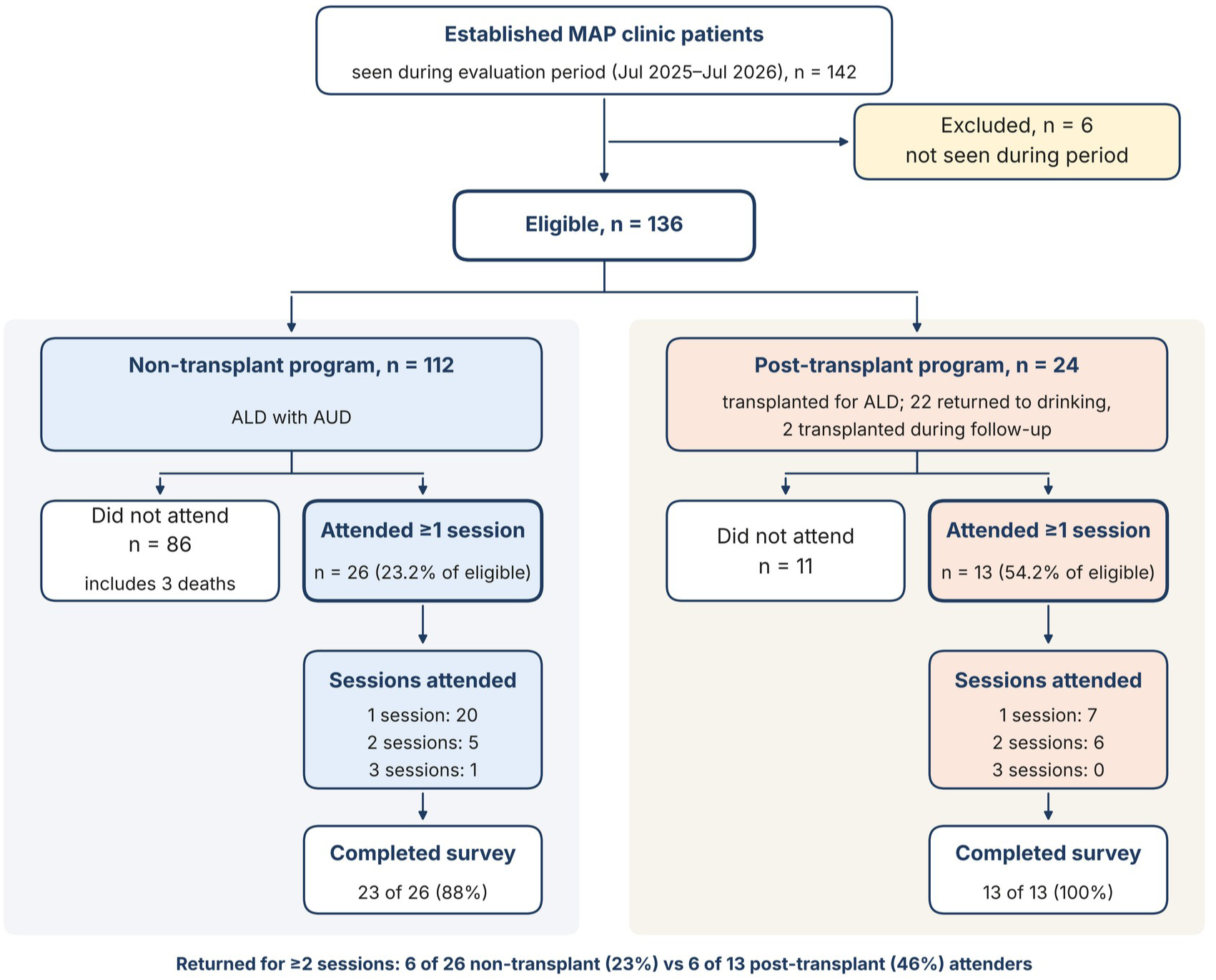
Patient flow from eligibility to survey completion, by program. The shared medical appointment was offered during routine clinic visits, and invitations were not systematically recorded. Of 24 post-transplant patients, 22 had returned to drinking after transplantation and 2 were transplanted during follow-up. ALD, alcohol-associated liver disease; AUD, alcohol use disorder; MAP, Multidisciplinary Alcohol-associated Liver Disease Program.

### Measures

Reach was the number of unique patients attending at least one session divided by the number eligible, per program. A booked appointment was an SMA encounter scheduled for one patient for one session; a patient was counted as attending if they joined the video session, and booked patients who did not join were counted as booked but not attended. Two attenders left early, one after 60 minutes for another appointment and one after 45 minutes because of connection problems (and was contacted by telephone afterward); both were counted as attending.

Attendance rate was attendances divided by booked appointments, and repeat participation was the number of attenders attending two or more sessions.

A locally developed telephone survey, administered by a research assistant to all attenders, assessed acceptability with six global items (0–10), ten experience items (1–5), and items on format preference. The composite score was the mean of five global items (internal consistency, Cronbach α = 0.91^18^); a sixth item, confidence in next steps, was analyzed separately. A top-box rating was prespecified as an overall rating of 9 or 10.

Characteristics at the first MAP visit were abstracted from the electronic health record using REDCap,^19^ including MELD-Na, cirrhosis and decompensation, DSM-5 AUD severity, and World Health Organization (WHO) drinking-risk level. WHO levels were classified by average daily consumption as low (1–40 g for men; 1–20 g for women), medium (41–60 g; 21–40 g), high (61–100 g; 41–60 g), or very high (>100 g; >60 g), with abstinence recorded separately; these differ from Alcohol Use Disorders Identification Test (AUDIT) risk zones. Neighborhood disadvantage was measured with the national Area Deprivation Index (ADI) percentile via the Neighborhood Atlas.^20^

### Statistical analysis

Continuous variables are reported as median (IQR) and categorical variables as n (%). In the non-transplant program, attenders and non-attenders were compared with the Mann-Whitney U and Fisher exact tests; the post-transplant program (n = 24) was summarized descriptively.

Relational and educational survey items were compared within respondents with the Wilcoxon signed-rank test. Confidence intervals for proportions used the Wilson method.^21^ The evaluation was not powered for subgroup comparisons, and p values are descriptive. A test record and duplicate entries were removed after checking survey responses against attendance records.

Analyses used Python 3 (pandas, SciPy, statsmodels). We used Claude (Anthropic, San Francisco, CA), a large language model, to assist with drafting and editing the manuscript text. All analyses were performed and verified by the authors, who reviewed all content and take full responsibility for it.

## Results

### Patient characteristics

Of 136 eligible patients, 112 were in the non-transplant and 24 in the post-transplant program (Figure 2; Table 1). Within the non-transplant program, attenders and non-attenders were similar in age, sex, race, ethnicity, insurance, and WHO drinking-risk level. Median MELD-Na was 15 among attenders and 11 among non-attenders (p = 0.06); with this sample size, the difference is uncertain. Nearly all patients had severe AUD. Patients lived in relatively disadvantaged neighborhoods (median ADI percentile 70; 43% in the most disadvantaged national quartile), with no difference between attenders and non-attenders (p = 0.91). In the post-transplant program, non-attenders were more often insured through Medicare (64% vs 23%).

**Table 1.** Characteristics of eligible patients by attendance, within each SMA program.

| **Characteristic** | **Attended** | **Never attended** | **p value** |
|---|---|---|---|
| **Panel A. Non-transplant AUD-ALD SMA: 112 eligible (26 attended, 86 never attended); 8 sessions** |  |  |  |
| Age, median (IQR) | 48 (42-61) | 49 (40-59) | 0.69 |
| Female sex | 13 (50%) | 36 (42%) | 0.50 |
| White race | 20 (77%) | 67 (78%) | 1.00 |
| Hispanic or Latino | 1 (4%) | 5 (6%) | 1.00 |
| Insurance |  |  |  |
| Commercial or private | 9 (35%) | 26 (30%) |  |
| Medicaid | 8 (31%) | 28 (33%) |  |
| Medicare | 8 (31%) | 25 (29%) |  |
| Uninsured | 1 (4%) | 7 (8%) |  |
| MELD-Na, median (IQR)<sup>*</sup> | 15 (10-21) | 11 (8-16) | 0.06 |
| ADI percentile, median (IQR)<sup>†</sup> | 76 (55-85) | 71 (54-87) | 0.91 |
| Cirrhosis present | 26 (100%) | 84 (98%) | 1.00 |
| Actively decompensated | 13 (50%) | 35 (41%) | 0.50 |
| WHO drinking risk<sup>‡</sup> |  |  | 0.24 |
| Abstinent | 16 (62%) | 57 (66%) |  |
| Low risk | 0 (0%) | 1 (1%) |  |
| Medium risk | 3 (12%) | 4 (5%) |  |
| High risk | 5 (19%) | 8 (9%) |  |
| Very high risk | 2 (8%) | 16 (19%) |  |
| **Panel B. Post-transplant SMA: 24 eligible (13 attended, 11 never attended); 4 sessions; descriptive only, too small to test** |  |  |  |
| Age, median (IQR) | 54 (37-59) | 47 (42-62) | — |
| Female sex | 6 (46%) | 6 (55%) | — |
| White race | 13 (100%) | 11 (100%) | — |
| Hispanic or Latino | 0 (0%) | 0 (0%) | — |
| Insurance |  |  | — |
| Commercial or private | 5 (38%) | 2 (18%) | — |
| Medicaid | 5 (38%) | 2 (18%) | — |
| Medicare | 3 (23%) | 7 (64%) | — |
| Uninsured | 0 (0%) | 0 (0%) | — |
| ADI percentile, median (IQR)<sup>†</sup> | 65 (45-72) | 63 (54-72) | — |
| Cirrhosis present | 2 (15%) | 0 (0%) | — |
| Actively decompensated | 2 (15%) | 0 (0%) | — |
| WHO drinking risk<sup>‡</sup> |  |  | — |
| Abstinent | 8 (62%) | 4 (36%) | — |
| Low risk | 0 (0%) | 2 (18%) | — |
| Medium risk | 1 (8%) | 0 (0%) | — |
| High risk | 2 (15%) | 2 (18%) | — |
| Very high risk | 2 (15%) | 3 (27%) | — |

Values are n (%) unless otherwise noted. Reach was 23.2% (26/112) for the non-transplant program and 54.2% (13/24) for the post-transplant program. Nearly all patients had severe AUD (≥6 DSM-5 criteria): 97% of the non-transplant and 96% of the post-transplant cohort. p values (Panel A only) are from the Fisher exact test for categorical variables and the Mann-Whitney U test for age, MELD-Na, and ADI; the WHO drinking-risk p value tests the five-level distribution (Monte Carlo estimate of the Fisher exact test). This evaluation was not powered for subgroup comparisons, and p values are descriptive. Panel B is reported descriptively because its cell sizes are too small for meaningful hypothesis testing.
<sup>\*</sup>MELD-Na is reported only for patients in whom it is clinically defined (cirrhotic, non-transplant); it is undefined after transplantation and is not shown in Panel B. In Panel A, MELD-Na was available for 26 attenders and 83 never-attenders.
<sup>†</sup>ADI, national Area Deprivation Index percentile (higher values indicate greater disadvantage).
<sup>‡</sup>WHO drinking-risk level by average daily consumption: low, 1–40 g (men) or 1–20 g (women); medium, 41–60 g or 21–40 g; high, 61–100 g or 41–60 g; very high, >100 g or >60 g. These levels are distinct from AUDIT risk zones.
Abbreviations: ADI, Area Deprivation Index; AUD, alcohol use disorder; AUD-ALD, alcohol use disorder-associated liver disease; AUDIT, Alcohol Use Disorders Identification Test; IQR, interquartile range; MELD-Na, Model for End-Stage Liver Disease-sodium; SMA, shared medical appointment; WHO, World Health Organization.

### Reach and attendance

Of 136 eligible patients, 39 (28.7%) attended at least one session. Reach was 54.2% (13/24; 95% CI 35–72) in the post-transplant program and 23.2% (26/112; 95% CI 16–32) in the non-transplant program (Table 2). Overall, 54 of 111 booked appointments were attended (48.6%). Repeat participation was limited: 12 of 39 attenders (31%) attended two or more sessions, 6 of 26 (23%) in the non-transplant and 6 of 13 (46%) in the post-transplant program (mean 1.3 and 1.5 sessions per attender). Three non-transplant patients, all non-attenders, died during the period, and one attender disengaged from the clinic.

**Table 2.** Implementation and attendance metrics, by SMA program. The two programs followed the same format for two clinically distinct populations. Twelve virtual sessions were delivered over one year (July 2025 to July 2026); overall reach was 39/136 (28.7%) and overall attendance was 54 of 111 booked appointments (48.6%).

| **Metric** | **Non-transplant AUD-ALD** | **Post-transplant** |
|---|---|---|
| **Eligibility and reach** |  |  |
| Patients eligible, n | 112 | 24 |
| Attended ≥1 session, n | 26 | 13 |
| Program reach, % (95% CI) | 23.2 (16-32) | 54.2 (35-72) |
| **Repeat participation (unique attenders)** |  |  |
| Attended 1 session, n (%) | 20 (77) | 7 (54) |
| Attended 2 sessions, n (%) | 5 (19) | 6 (46) |
| Attended ≥3 sessions, n (%) | 1 (4) | 0 (0) |
| Mean sessions per attender | 1.3 | 1.5 |
| **Sessions delivered** |  |  |
| Sessions, n | 8 | 4 |
| Date range | Jul 2025 - Jul 2026 | Oct 2025 - May 2026 |
| **Cohort status during evaluation period** |  |  |
| Deceased, n | 3 | 0 |
| Disengaged from clinic, n | 1 | 0 |

Reach = unique patients attending ≥1 session / eligible patients. Attendance rate = total attendances / total booked appointments. A booked appointment is an SMA encounter scheduled for one patient for one session; same-day cancellations and no-shows are counted as booked but not attended. Repeat participation and mean sessions per attender are from the patient-level attendance record (52 attendances); the overall attendance rate is from the session roster (54 attendances). 95% CIs by the Wilson method. Programs were defined by liver transplant status; two patients attended non-transplant sessions before transplantation and post-transplant sessions afterward and are analyzed in the post-transplant program, so session-level attendance is reported overall rather than by program.
Abbreviations: AUD-ALD, alcohol use disorder-associated liver disease; CI, confidence interval; SMA, shared medical appointment.

### Acceptability

Thirty-six of 39 attenders (92%) completed the survey (Table 3). The median composite score was 9.0 (IQR 8.6–9.6), and 21 respondents (58%; 95% CI 42–73) gave a top-box rating.

**Table 3.** Patient-reported acceptability of the SMA (n = 36 survey respondents) Of 39 patients who attended at least one SMA session, 36 completed the satisfaction survey (92%) and 3 declined; one additional non-attender who was contacted also declined, and one test record was excluded. Acceptability was high overall: the composite satisfaction score had a median of 9.0 (IQR 8.6 to 9.6) and 58% gave a top-box overall rating of 9-10. Ratings were consistently higher for relational aspects (communication, peer support) than for educational aspects (understanding of disease and treatment); within respondents this difference was significant (Wilcoxon p < 0.001).

| **Item** | **Mean (SD)** | **Median** | **IQR** | **% favorable** |
|---|---|---|---|---|
| **Global ratings (0-10 scale; % rating 9-10)** |  |  |  |  |
| Overall rating of the visit | 8.53 (1.36) | 9 | 8-10 | 58% |
| Comfort with the group format | 8.50 (1.44) | 9 | 8-10 | 56% |
| Helpfulness of the integrated team | 8.86 (1.29) | 9 | 8-10 | 67% |
| Likelihood of attending again | 8.78 (2.15) | 10 | 9-10 | 75% |
| Likelihood of recommending | 9.06 (1.72) | 10 | 9-10 | 75% |
| Composite satisfaction (5 items; alpha = 0.91) | 8.74 (1.39) | 9.00 | 8.6-9.6 | - |
| Top-box overall rating (9-10) | - | - | - | 58% (95% CI 42-73) |
| **Self-efficacy (0-10; reported separately from composite)** |  |  |  |  |
| Confidence in next steps | 9.14 (1.15) | 10 | 8-10 | 72% |
| **Experience items (1-5 agreement; % scoring 4-5)** |  |  |  |  |
| Quality of communication | 4.50 (0.65) | 5 | 5 | 92% |
| Value of peer support | 4.22 (0.76) | 4 | 4-5 | 86% |
| Adequacy of privacy | 4.08 (0.81) | 4 | 4-5 | 83% |
| Comfort / reduced stigma | 4.03 (1.18) | 4 | 4-5 | 78% |
| Questions answered | 3.92 (1.00) | 4 | 3-5 | 64% |
| Enough personal attention | 3.81 (0.98) | 4 | 3-5 | 53% |
| Usefulness of information | 3.56 (0.88) | 3 | 3-4 | 47% |
| Understanding of support options | 3.47 (1.03) | 3 | 3-4 | 42% |
| Understanding of liver disease | 3.14 (0.96) | 3 | 3-4 | 28% |
| Understanding of AUD treatment | 3.11 (1.24) | 3 | 2-4 | 33% |

Items within each block are ordered by mean. “% favorable” = percent rating 9-10 (0-10 items) or 4-5 (1-5 items). The 5-item composite excludes “confidence in next steps,” which measures self-efficacy rather than satisfaction and correlated weakly with the other items (Cronbach alpha rises from 0.87 to 0.91 on its removal); it is reported separately. Satisfaction did not differ meaningfully by program (composite median 9.0 in both; top-box 61% non-transplant vs 54% post-transplant), though the post-transplant subgroup (n=13) is small.
Additional single items: 16/36 (44%) would have preferred an individual visit, 8 (22%) preferred the group format, and 12 (33%) had no preference (non-transplant, n = 23: individual 9, group 5, no preference 9; post-transplant, n = 13: individual 7, group 3, no preference 3). Compared with a typical one-on-one visit, 21 (58%) rated the SMA about the same, 8 (22%) better, and 7 (19%) somewhat worse (non-transplant: better 6, same 12, worse 5; post-transplant: better 2, same 9, worse 2).
Abbreviations: AUD, alcohol use disorder; CI, confidence interval; IQR, interquartile range; SD, standard deviation; SMA, shared medical appointment.

Relational items, particularly communication and peer support, were rated higher than educational items on understanding of liver disease and AUD treatment (p < 0.001). Sixteen respondents (44%) would have preferred an individual visit, 8 (22%) preferred the group format, and 12 (33%) had no preference; preference for an individual visit was reported by 9 of 23 (39%) non-transplant and 7 of 13 (54%) post-transplant respondents. Satisfaction was similar in the two programs.

## Discussion

In this first description of SMAs in ALD, virtual SMAs co-led by an addiction psychiatrist and a transplant social worker were sustained for a year with existing staff and rated highly by patients who attended, including patients from disadvantaged neighborhoods and liver transplant recipients. Reach, however, was modest, especially in the non-transplant program, and fewer than a third of attenders returned. Because continued drinking is the principal driver of disease progression and graft loss, how best to deliver addiction care inside liver clinics is a hepatology question, not only an addiction one.^5^

Reach was more than twice as high in the post-transplant program. Patients transplanted for ALD are selected through the transplant evaluation in part for demonstrated engagement and adherence, so higher uptake may reflect who is transplanted as much as the program itself. They are also fewer and embedded in lifelong structured follow-up, whereas non-transplant patients are more numerous, more heterogeneous, and earlier in their course, a group in whom sustained engagement is classically difficult.^3,4^ Post-transplant attenders were also twice as likely to return (46% vs 23%), so the transplant program engaged patients both more broadly and more durably. Even so, fewer than half returned in either program; reach and repeat participation capture distinct aspects of engagement and should be reported together. Prior SMA studies in substance use disorders have reported retention among enrolled patients, with a median 6-month retention of 72.9%, rather than population-level reach.^14^

Low reach is itself an important finding for a model that requires protected clinician time. Several explanations are plausible. Invitations were made opportunistically, so some eligible patients were likely never offered the SMA; a fixed monthly session is harder for patients with fluctuating health, work, or caregiving demands; some patients may be uncomfortable discussing alcohol in a group; and many simply prefer individual care. Programs adopting this model should pair it with systematic invitation, reminders, and monitoring of uptake, and should ask non-attenders directly about their reasons.

Consistent with the broader SMA literature,^22^ acceptability was high, and patients valued relational aspects of the visit far more than education. Many patients already knew a great deal about addiction, and sessions were driven largely by patients speaking with one another; in the post-transplant program, patients at different stages after transplantation compared expectations with experience and mentored one another. These visits may therefore be best designed around peer interaction rather than didactic content. Nearly half of respondents, including 54% of post-transplant respondents, would have preferred an individual visit, so SMAs are best positioned as one option alongside individual care rather than a replacement.^7^

The model also reached patients from markedly disadvantaged neighborhoods without a deprivation-based gap in participation, suggesting that virtual group care can extend integrated services across the socioeconomic spectrum rather than widen disparities. This matters for a population that is frequently stigmatized and, in the transplant context, sometimes penalized for past drinking.^23^

Several features may aid replication. Each session required two clinicians, used a parallel structure that combined group support with individual medical management in a single encounter, and was billed as standard clinic visits, although protected time and scheduling support were needed. Connection problems, scheduling errors, and mid-session drop-offs occurred; sending meeting links directly by email helped. Given its higher reach and return, routinely offering the SMA to patients transplanted for ALD could extend addiction support and post-transplant follow-up within one visit, a priority given that sustained abstinence is a recognized transplant-center quality metric.

Strengths include a complete clinic-based denominator abstracted from the health record, neighborhood-level deprivation data, and a 92% survey completion rate. The evaluation also has limitations. It was single-center, small, and restricted to English-speaking patients.

Invitations were not recorded, so decliners could not be distinguished from patients never approached. The survey was completed only by attenders, was locally developed and unvalidated, and was administered by clinic-affiliated staff, which may have introduced social-desirability bias. It did not include standardized alcohol measures such as the AUDIT; AUDIT scores are recorded in routine care but were not linked to SMA attendance in this quality-improvement evaluation. We did not evaluate drinking or liver outcomes, and there was no comparison group; because attendance was voluntary and self-selected, outcome differences between attenders and non-attenders could not have been attributed to the SMA.

In conclusion, virtual SMAs were a feasible and acceptable way to extend integrated addiction care in an ALD clinic, but reach was modest and repeat attendance limited, so the model is best viewed as a complement to individual care. Systematic invitation, attention to the reasons patients do not attend, and evaluation of drinking and liver outcomes, using standardized measures such as the AUDIT and phosphatidylethanol against an appropriate comparison group, are the next steps. A separate study linking SMA participation to drinking and liver outcomes has received Institutional Review Board approval.

## Declarations

### Ethics approval and consent

Cleveland Clinic Research Administration determined on February 9, 2026, that this quality-improvement evaluation did not constitute human-subjects research; it was therefore exempt from Institutional Review Board review. Verbal informed consent was obtained from all patients before survey administration.

### Author contributions

Akhil Anand: conceptualization, methodology, investigation, data curation, formal analysis, drafting and revision of the manuscript. Wilhemina Koomson, Meghan Reagan, Mariah Husted, Austin Minnick, and Angela Dockus: conceptualization, investigation, and critical revision of the manuscript. Aswini Ramachandra Srinivasulu Chetty: conceptualization, investigation, data curation, and critical revision of the manuscript. Yee Hui Yeo: conceptualization, formal analysis, and critical revision of the manuscript. All authors approved the final draft submitted.

### Data availability

The data contain information from patient health records and are not publicly available. De-identified data supporting the findings are available from the corresponding author on reasonable request, subject to institutional approval.

### Reporting guideline

This report follows SQUIRE 2.0; the completed checklist is appended.

## References

1. Huang DQ, Terrault NA, Tacke F, et al. Global epidemiology of cirrhosis: aetiology, trends and predictions. Nat Rev Gastroenterol Hepatol 2023;20:388–98.

2. Jophlin LL, Singal AK, Bataller R, et al. ACG clinical guideline: alcohol-associated liver disease. Am J Gastroenterol 2024;119:30–54.

3. Zemore SE, Ware OD, Gilbert PA, et al. Barriers to retention in substance use treatment: validation of a new, theory-based scale. J Subst Abuse Treat 2021;131:108422.

4. Dacosta-Sánchez D, González-Ponce BM, Fernández-Calderón F, et al. Retention in treatment and therapeutic adherence: how are these associated with therapeutic success? An analysis using real-world data. Int J Methods Psychiatr Res 2022;31:e1929.

5. Kim SH, Deutsch-Link S, Buttenheim AM, et al. Barriers and facilitators of alcohol use disorder treatment for alcohol-associated liver disease: a systematic review. Am J Gastroenterol 2026;121:1312–25.

6. Kirsh SR, Aron DC, Johnson KD, et al. A realist review of shared medical appointments: how, for whom, and under what circumstances do they work? BMC Health Serv Res 2017;17:113.

7. Ramdas K, Darzi A. Adopting innovations in care delivery: the case of shared medical appointments. N Engl J Med 2017;376:1105–7.

8. Edelman D, McDuffie JR, Oddone E, et al. Shared Medical Appointments for Chronic Medical Conditions: A Systematic Review. Washington, DC: Department of Veterans Affairs; 2012.

9. Tang MY, Graham F, O’Donnell A, et al. Effectiveness of shared medical appointments delivered in primary care for improving health outcomes in patients with long-term conditions: a systematic review of randomised controlled trials. BMJ Open 2024;14:e067252.

10. Berger R, Pulido C, Lacro J, et al. Group medication management for buprenorphine/naloxone in opioid-dependent veterans. J Addict Med 2014;8:415–20.

11. Suzuki J, Zinser J, Klaiber B, et al. Feasibility of implementing shared medical appointments (SMAs) for office-based opioid treatment with buprenorphine: a pilot study. Subst Abus 2015;36:166–9.

12. Roll D, Spottswood M, Huang H. Using shared medical appointments to increase access to buprenorphine treatment. J Am Board Fam Med 2015;28:676–7.

13. Sokol R, Albanese M, Albanese C, et al. Implementing group visits for opioid use disorder: a case series. Subst Abus 2020;41:174–80.

14. Sehgal K, Leal AC, Dos Santos Barbetta LM, et al. Shared medical appointments for substance use disorders: a systematic review. Subst Use Addctn J 2026;47:1288–96.

15. Sengupta S, Anand A, Yang Q, et al. The impact of integrated care on clinical outcomes in patients with alcohol-associated liver disease: early outcomes from a multidisciplinary clinic. Hepatol Commun 2025;9:e0603.

16. Proctor E, Silmere H, Raghavan R, et al. Outcomes for implementation research: conceptual distinctions, measurement challenges, and a research agenda. Adm Policy Ment Health 2011;38:65–76.

17. Ogrinc G, Davies L, Goodman D, et al. SQUIRE 2.0 (Standards for QUality Improvement Reporting Excellence): revised publication guidelines from a detailed consensus process. BMJ Qual Saf 2016;25:986–92.

18. Tavakol M, Dennick R. Making sense of Cronbach’s alpha. Int J Med Educ 2011;2:53–5.

19. Harris PA, Taylor R, Thielke R, et al. Research electronic data capture (REDCap): a metadata-driven methodology and workflow process for providing translational research informatics support. J Biomed Inform 2009;42:377–81.

20. Kind AJH, Buckingham WR. Making neighborhood-disadvantage metrics accessible: the Neighborhood Atlas. N Engl J Med 2018;378:2456–8.

21. Wilson EB. Probable inference, the law of succession, and statistical inference. J Am Stat Assoc 1927;22:209–12.

22. Axtens MJ, Wood-Bradley R, Kloot K, et al. Acceptability and value of shared medical appointments in a non-GP specialist context. Intern Med J 2025;55:1024–7.

23. Aillaud-De-Uriarte D. Blaming the patient: the ethical failures of responsibility-based liver transplant policy in alcohol use disorder. Bioethics 2026. doi:10.1111/bioe.70130

